# Bilateral cortical and subcortical morphometry in unilateral cerebral palsy: distributed hemispheric alterations but limited functional prediction

**DOI:** 10.64898/2026.12.22.26371225

**Authors:** Alexandra Kalkantzi, Roslyn N. Boyd, Kerstin Pannek, Els Ortibus, Leanne Sakzewski, Koa Whittingham, Dieter Baeyens, Lisa Mailleux, Hilde Feys, Alex Pagnozzi

## Abstract

Early brain injury in unilateral cerebral palsy (uCP) is associated with widespread morphometric alterations. However, the extent of these alterations relative to typical hemispheric organization and their relevance to functional variability remain unclear. This study investigated regional brain morphometry in uCP and its relationship with bimanual performance and daily-life executive functions (EF). Quality-inspected structural MRIs from 50 children and adolescents with uCP across two cohorts and 17 participants as reference group, aged 7-18, were processed using FastSurfer. Bilateral lobar cortical surface area, cortical thickness, folding, and cerebral/subcortical volumes were extracted. Linear mixed-effects models examined between-group, within-group differences, and group-by-hemisphere interactions, accounting for side of motor impairment. Repeated-nested cross-validated elastic-net regressions evaluated whether morphometric measures improved prediction of functional outcomes. Partial Spearman’s correlations examined morphometry-function associations. P-values were corrected with 5% false discovery rate (FDR). Compared to the reference group, participants with uCP showed smaller contralateral frontal, parietal, cingulate surface area, thalamic and cerebral white matter volumes (pFDR≤0.043). Group-by-hemisphere interactions (pFDR≤0.021) indicated lower morphometric values in the contralateral hemisphere. Interhemispheric differences showed lower contralateral values in uCP, but were bidirectional in the reference group. Morphometric measures provided little predictive value for bimanual performance or daily-life EF (median out-of-sample R²: -0.257 to 0.045). No morphometry-function associations were retained (pFDR≥0.248). Early brain injury in uCP is associated with regional morphometric asymmetries that extend beyond typical anatomical lateralization. Despite these alterations, morphometry alone provided limited insight into functional variability, highlighting the need to integrate complementary neuroimaging measures to better understand structure-function relationships.

## INTRODUCTION

Cerebral palsy (CP) results from injury to the developing brain and is characterized by substantial heterogeneity in neurological and functional outcomes (Dan et al., 2025). In unilateral CP (uCP), motor impairments affect predominantly one side of the body and interfere with bimanual activities (Klingels et al., 2018). Early brain injury may also affect cognitive functions, including executive functions (EF) (Stadskleiv, 2020), which support goal-directed behavior through processes such as inhibition, working memory and cognitive flexibility (Diamond, 2013). Recent work in children with uCP has shown associations between daily-life EF and both bimanual performance and objectively measured bimanual coordination (Kalkantzi et al., 2025, 2026), suggesting that motor and cognitive variability may partly reflect common consequences of altered brain development.

Magnetic resonance imaging (MRI) provides an opportunity to investigate the neuroanatomical basis of this variability. Conventional lesion classifications (Fiori et al., 2014; Himmelmann et al., 2017; Krägeloh-Mann & Horber, 2007) have contributed substantially to understanding functional outcomes in uCP (Mailleux et al., 2017; Simon-Martinez et al., 2018), but may not fully capture the anatomical heterogeneity between children with similar clinical presentations (Simarro et al., 2025). Quantitative MRI allows a more detailed characterization of brain morphology. Previous studies have identified morphometric alterations across both hemispheres, including cortical shape, thickness, surface area, gyrification, and regional tissue volumes (Al Harrach et al., 2019; Pagnozzi et al., 2017, 2020; Scheck et al., 2014; Shinde et al., 2023; Simarro et al., 2025). However, these studies have differed in their anatomical scope, morphometric measures and populations, including neonatal and perinatal stroke, as well as uCP. Given the predominantly unilateral motor presentation of uCP, morphometric differences can be considered relative to the more affected side (contralateral/ipsilateral) as well as relative to anatomical hemispheres (left/right). Because interhemispheric asymmetries are also present in typical development (Kong et al., 2018), differentiating injury-associated morphometric alterations from typically occurring hemispheric differences is essential to understanding brain morphology in uCP.

The relationship between brain structure and upper-limb function in uCP has been investigated using both conventional lesion classifications (Crichton et al., 2020; Mailleux et al., 2017; Simon-Martinez et al., 2018) and quantitative measures of lesion burden (Pagnozzi, Dowson, Doecke, et al., 2016). A few studies assessed the relation with morphological measures such as regional cortical shape (Pagnozzi, Dowson, Fiori, et al., 2016; Pagnozzi, Shen, et al., 2016), tissue volumes, and lesion characteristics, providing further evidence of relationships with motor outcomes (Pagnozzi et al., 2020). Together, these findings suggest that bimanual performance is related to structural characteristics extending beyond primary motor regions. However, the relationships between jointly considered bilateral cortical and subcortical morphometric characteristics and bimanual performance remain incompletely understood.

The neuroanatomical correlates of EF in uCP are less well established. While frontal involvement has been linked to specific EF constructs (Crichton et al., 2020), associations between regional lesion burden and daily-life EF have been inconsistent (Laporta-Hoyos et al., 2022; Pagnozzi, Dowson, Fiori, et al., 2016). Quantitative MRI studies have similarly reported limited predictive performance of cortical shape measures and no significant associations between morphometry and daily-life EF (Pagnozzi, Dowson, Doecke, et al., 2016; Shinde et al., 2023). Given that both motor and EF rely on distributed cortical and subcortical systems rather than isolated regions (Crichton et al., 2020; Diamond, 2013; Swinnen & Gooijers, 2015; Swinnen & Wenderoth, 2004), investigating individual and combined bilateral morphometric measures may provide complementary information about their neuroanatomical correlates.

This exploratory study investigated regional brain morphometry and its functional relevance in children and adolescents with uCP. First, we compared regional brain morphometry between children with uCP and reference participants. We then examined morphometric differences between the hemispheres within each group and investigated whether the differences observed in uCP deviated from the corresponding left/right differences in the reference group. Second, we evaluated whether bilateral morphometric measures, organized according to most affected side (contralateral/ipsilateral) or anatomy (left/right), improved out-of-sample prediction of bimanual performance and daily-life EF. Third, we explored age-adjusted associations between morphometric measures and functional outcomes (i.e., bimanual performance, daily-life EF).

## METHODS

### Participants

Participants were recruited into studies conducted at the University of Queensland Cerebral Palsy and Rehabilitation Research Centre, Brisbane, Australia, from the MiTii (2011-2014) (Boyd et al., 2013) and PREDICT-CP (2016-2020) (Boyd et al., 2017) cohorts. Both studies included children and adolescents collectively spanning 7-18 years, with physician-confirmed CP. For the present study, participants with predominantly spastic uCP, available T1-weighted images, and available clinical outcome data were included. Demographic characteristics, side of motor impairment, Manual Ability Classification System level (MACS)(Eliasson et al., 2006) and co-occurring autism spectrum disorder, attention-deficit/hyperactivity disorder, and intellectual disability were recorded. Where available, brain lesion distribution was also reported (Fiori et al., 2014). These data were used for descriptive characterization of the sample. A reference sample of 17 children and adolescents from the MiTii cohort was additionally included to characterize typical hemispheric organization.

### Image acquisition

Participants underwent a T1 Magnetization Prepared Rapid Gradient Echo (MPRAGE) scanning using a 3T Siemens Magnetom Prisma scanner (PREDICT-CP) and a 3T Siemens Trio scanner (MiTii; Siemens Healthineers, Erlangen, Germany). Scanning parameters were: repetition time (TR) = 1,900 ms, echo time (TE) = 2.32 ms, inversion time (TI) = 900 ms, flip angle = 9°, and slice thickness = 0.9 mm.

### Image preprocessing

All images were inspected for motion artifacts and were characterized as good, fair, poor, or unusable by AK (Backhausen et al., 2016), subsequently undergoing a three-step preprocessing pipeline. First, N4 bias-field correction (Tustison et al., 2010) was applied to reduce spatial intensity non-uniformities. Second, HD-BET (Isensee et al., 2019) was used for automated brain extraction, separating brain tissue from extracranial structures. Finally, images flagged with large cystic lesions were separately preprocessed to retrieve a lesion mask, computed from the difference between the brain mask and the cerebral tissue. With this lesion mask, FastSurfer-LIT (Pollak et al., 2025) was used to correct all lesion-overlapping voxels and/or surface vertices from the derived regional measures. Consequently, the analyzed cortical and subcortical estimates reflected retained, non-lesioned tissue rather than the synthetically generated tissue.

### Image segmentation

Following preprocessing, the T1-weighted images were processed using FastSurfer (v2.4.2+7e53343) (Henschel et al., 2020), a deep learning-based pipeline for automated whole-brain segmentation and cortical surface reconstruction, based on the FreeSurfer processing pipeline. FastSurfer was executed in a Singularity container on a high-performance computing cluster, using the official FastSurfer Docker image. The FastSurfer segmentation module delineated cortical and subcortical structures, while the recon-surf module reconstructed the white-matter and pial surfaces and estimated cortical morphology. Cortical regions were parcellated according to the Desikan-Killiany-Tourville (DKT) atlas (Klein & Tourville, 2012). Segmentations were visually inspected using ITK-Snap (Yushkevich et al., 2006) for anatomical plausibility from AK and cross-checked by AP.

### Extraction of morphometric measures

FastSurfer-derived morphometric measures included surface area (i.e., total cortical surface area within each parcel, mm²), cortical thickness (i.e., mean cortical thickness across vertices within each parcel, mm), folding index (i.e., a dimensionless measure of regional cortical folding based on integrated local surface curvature), and volume (i.e., total volume of each anatomical structure, mm³) (Backhausen et al., 2016). DKT parcels were aggregated into frontal, parietal, temporal, and occipital lobes separately within each hemisphere to characterize cortical morphometry at an anatomically interpretable scale. Surface area and folding index were summed across constituent DKT parcels, whereas cortical thickness was calculated as a surface-area-weighted mean of parcel-level thickness values. Given evidence that motor and EF rely on distributed networks (Swinnen & Wenderoth, 2004) rather than isolated cortical parcels, aggregation at the lobar level was considered an appropriate compromise between anatomical specificity and statistical stability. The cingulate cortex was retained separately because of its distinct anatomical and functional organization. Lobar aggregation was performed at the level of the extracted morphometric measures following the FreeSurfer cortical parcellation recommendations (FreeSurfer, 2021). Subcortical measures comprised bilateral thalamic, caudate, and lenticular nucleus volume (derived as the sum of putamen and pallidum volumes within each hemisphere). Finally, global measures included cerebral white matter and cortical grey matter volume. **Figure 1** illustrates the preprocessing pipeline and morphometric measures extracted.

**Figure 1.**
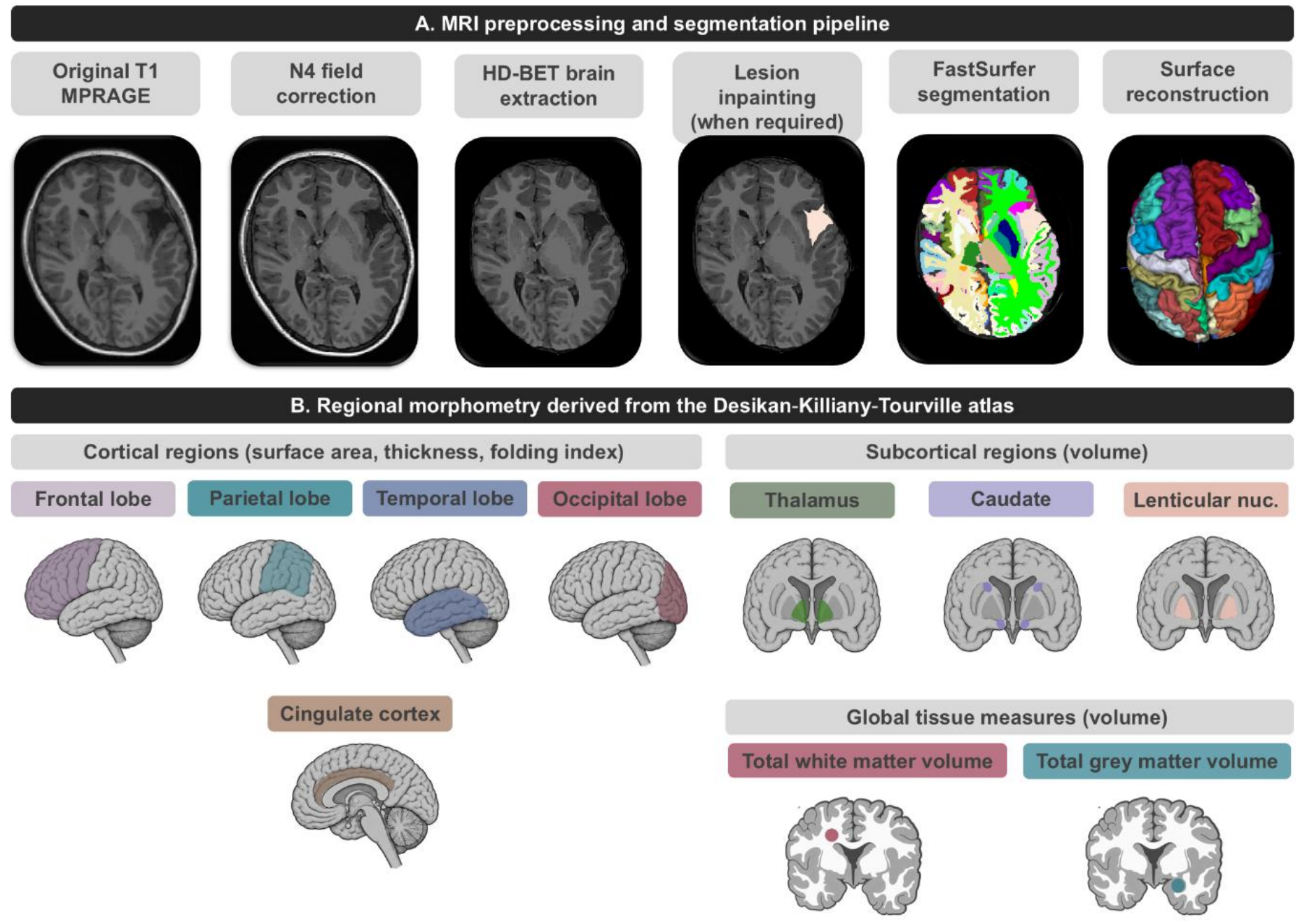
MRI preprocessing, segmentation, and morphometric measure extraction Beyond the anatomical left/right characterization, morphometric measures in uCP were additionally organized according to clinical laterality, with hemispheres designated as contralateral (i.e., the more affected hemisphere) or ipsilateral (i.e., the less affected hemisphere) to the more affected hand. This designation was independent of the anatomical distribution and severity of brain pathology and did not imply strictly unilateral pathology. For TDC, the same measures were extracted bilaterally using the identical pipeline, without lesion inpainting, and hemispheric labels were retained as left and right.

### Bimanual performance and executive function assessments

Bimanual performance was assessed using the Assisting Hand Assessment (AHA), a semi-structured, video-recorded assessment of spontaneous use of the affected hand during bimanual activities (Krumlinde-Sundholm & Eliasson, 2003). Performance across items is converted to a 0-100 logit scale, with higher scores indicating better bimanual performance. Daily-life EF were assessed using the Behavior Rating Inventory of Executive Function (BRIEF), an 86-item parent reported questionnaire comprising eight subscales: Inhibition, Flexibility, Emotional control, Initiative, Working memory, Planning & organization, Order, and Monitor (Gioia et al., 2000). Sum of subscales provides three summary indices: Behavior Regulation Index, Metacognition Index and Global Executive Composite. Age-adjusted T-scores were used to describe the sample, whereas raw subscale scores were used in the statistics, because age was included as a covariate. Analyses focused on the individual BRIEF subscales to characterize specific EF domains. Psychometric properties of all clinical assessments in children with CP have been previously reported (Holmefur & Krumlinde-Sundholm, 2016; Krumlinde-Sundholm et al., 2007; Louwers et al., 2016; Piovesana et al., 2015).

### Statistical analysis

Descriptive statistics were used to characterize the study samples as mean and standard deviation or median and interquartile range, as appropriate. Visually identified outliers were retained to preserve population heterogeneity. To assess potential selection of the final sample, included and excluded participants were compared on available clinical outcomes using analysis of covariance adjusted for age. Unsuccessful segmentation cases were summarized by cohort, sex, and side of motor impairment. The following three quantitative techniques were implemented to address the main research aims (**Figure 2**).

**Figure 2.**
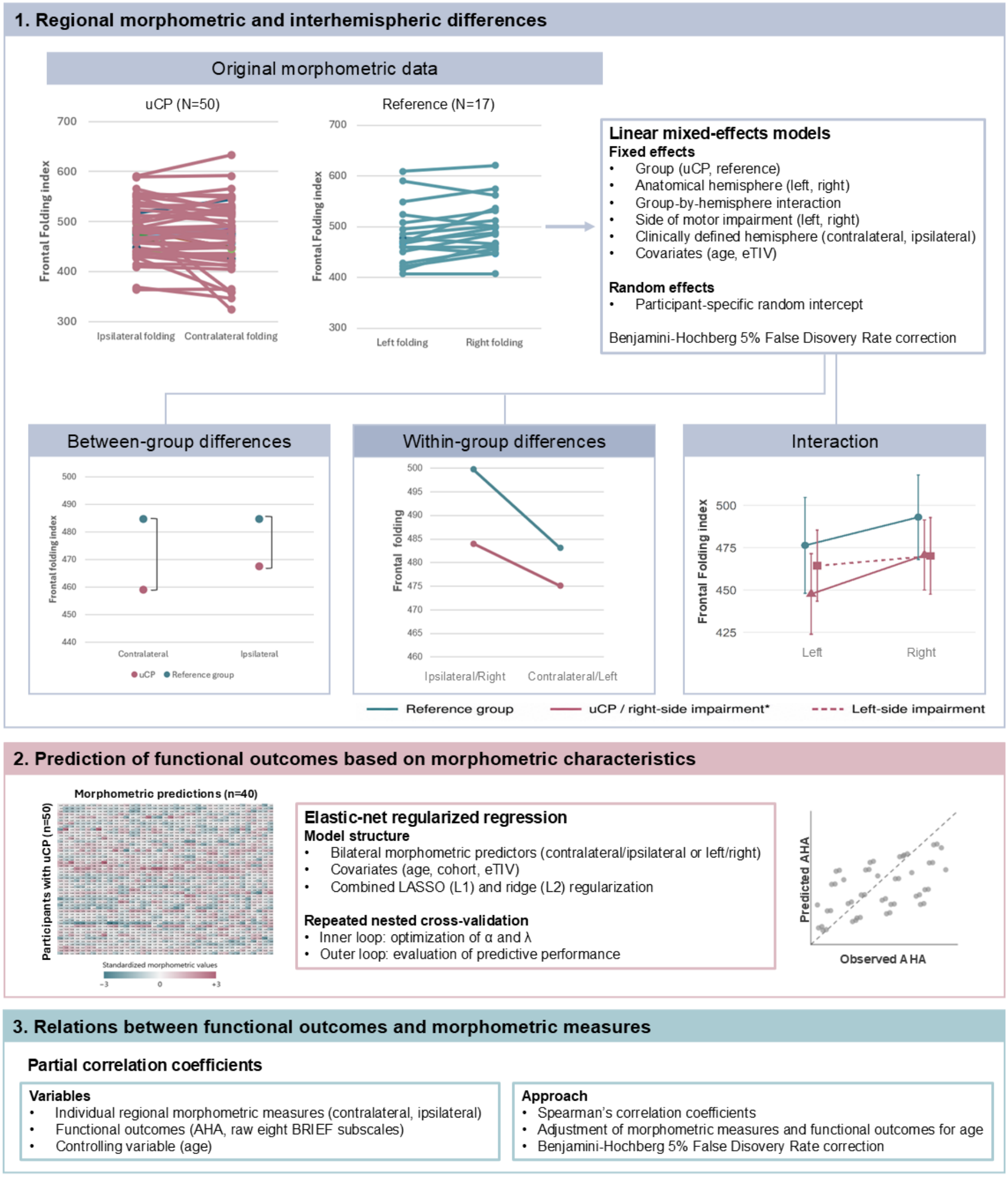
Overview of statistical techniques *N, sample size; uCP, unilateral cerebral palsy; eTIV, estimated intracranial volume; AHA, Assisting Hand Assessment; BRIEF, Behavior Rating Inventory of Executive Function*

#### 1. Regional morphometric and interhemispheric differences

To characterize anatomical alterations in uCP, we first examined between- and within-group morphometric differences, fitting linear mixed-effects models (LMMs) separately for each regional morphometric measure (Molenberghs, 2011). LMMs combine fixed effects, which estimate systematic differences at the population level, with random effects, which account for participant-specific variability and the dependency of repeated observations.

The fixed effects included group (uCP/reference group), anatomical hemisphere (left/right), and their interaction. To account for clinical laterality in uCP, two additional fixed effects were included: side of motor impairment (left/right) and clinically defined hemisphere (contralateral/ipsilateral to the more affected hand). This model structure allowed morphometric differences to be examined from both anatomical and clinical perspectives. Age and estimated total intracranial volume (eTIV) were included as covariates. Based on estimated marginal means, three sets of contrasts were examined:

i. Between-group differences: Morphometric values of the contralateral and ipsilateral hemispheres in uCP were compared with those of the anatomically corresponding hemispheres in the reference group.
ii. Within-group differences: Interhemispheric differences were examined between the contralateral and ipsilateral hemispheres in uCP and the left and right hemispheres in the reference group.
iii. Group-by-hemisphere interaction: To investigate whether interhemispheric differences in uCP deviated in magnitude or direction from those observed in the reference group, contralateral/ipsilateral differences in uCP were compared with the corresponding anatomical differences in the reference group (left/right for right-sided motor impairment and right/left for left-sided motor impairment). These two contrasts were tested jointly, yielding a single interaction p-value per region and morphometric measure.

Significant joint interactions were further explored with post-hoc contrasts to define whether interhemispheric differences in uCP differed from the corresponding anatomical left/right differences in the reference group, separately for children with uCP and left- or right-sided motor impairment. Residual normality, homoscedasticity, and linearity were assessed. Given indications of heteroscedasticity, participant-level cluster-robust variance estimation with small-sample correction (CR2) was used (Huang et al., 2023), retaining morphometric measures in their original units.

#### 2. Elastic-net regularized regression

To evaluate if combinations of morphometric measures could predict bimanual performance and daily-life EF, separate elastic-net regression models were fitted for the AHA and each of the eight BRIEF subscales. Given that organizing morphometric measures according to clinical laterality may obscure anatomically lateralized brain-function relationships, elastic-net models were fitted with morphometric measures organized according to clinically-impaired side (contralateral/ipsilateral) and anatomical hemispheres (left/right). Elastic-net regression was selected to accommodate the relatively high predictor-to-sample-size ratio and the correlations among morphometric measures. This approach combines LASSO (L1) and ridge (L2) regularization, allowing both variable selection and coefficient shrinkage (Zou & Hastie, 2005). The balance between both forms of regularization is determined by the hyperparameter alpha, whereas lambda controls the overall strength of regularization.

Model development and evaluation used repeated nested five-fold cross-validation. Within each outer training sample, five-fold cross-validation was used to optimize alpha and lambda by minimizing mean squared error. Alpha ranged from 0 to 1 in increments of 0.1, and for each alpha, a regularization path of up to 100 lambda was evaluated (Friedman et al., 2010). The combination yielding the lowest cross-validation mean squared error was selected. This procedure was repeated across 20 different five-fold partitions of the data to reduce dependence on a single allocation of participants to folds (Varoquaux, 2018).

For each outcome, a model including age, cohort, eTIV as fixed unpenalized covariates, and the morphometric measures as penalized covariates, was built. A model including the three covariates only was built as the baseline. Predictors in the elastic-net models were internally standardized, while outcome measures and covariates were retained on their original measurement scales. Model performance was quantified using out-of-sample R^2^ and root-mean-square error (RMSE) (Otse et al., 2025). Out-of-sample R^2^ compared prediction error from the fitted model with prediction based on the mean outcome of the corresponding outer training sample; positive values indicated better prediction than this benchmark, whereas negative values indicated poorer prediction. RMSE quantified prediction error in AHA-logits and BRIEF raw scores, with lower values indicating better predictive accuracy. For each of the 20 repetitions, predictions from the five outer test folds were pooled to calculate one out-of-sample R^2^ and RMSE value. These performance estimates were then summarized across repetitions using median and interquartile range.

#### 3. Relation between morphometric and functional outcome measures

The relation between contralateral/ipsilateral morphometric measures and functional outcome measures (i.e., AHA, BRIEF subscales) was estimated with partial Spearman’s correlations, controlling for age. Coefficients were interpreted as very weak (<0.20), weak (0.20-0.39), moderate (0.40-0.59), strong (0.60-0.79), or very strong (≥0.80).

To account for multiple testing, p-values were adjusted using the Benjamini-Hochberg procedure, controlling the False Discovery Rate (FDR) at 5% (Benjamini Joav & Hochberg Yosef, 1995) in the LMM and correlation analyses. Statistical analyses were conducted in R (version 4.5.2; R Foundation for Statistical Computing, Vienna, Austria).

## RESULTS

### Participants

Of the 87 participants with uCP and available MRI, four lacked the clinical outcome data required for inclusion. Of the remaining 83 participants, 33 were excluded because of unsuccessful segmentation or insufficient surface-reconstruction quality, attributed to four distinct issues: voxel-level label fragmentation (n=5), systematic right-frontal under-segmentation (n=18), perilesional under-segmentation (n=8) or combination of right-frontal and perilesional under-segmentation (n=2) (**Figure Appendix 1**). Fifty participants comprised the final sample (**Figure 3**). Twenty images of the reference group were also processed, of whom three were excluded because of systematic right-frontal under-segmentation, resulting in a final reference sample of n=17.

**Figure 3.**
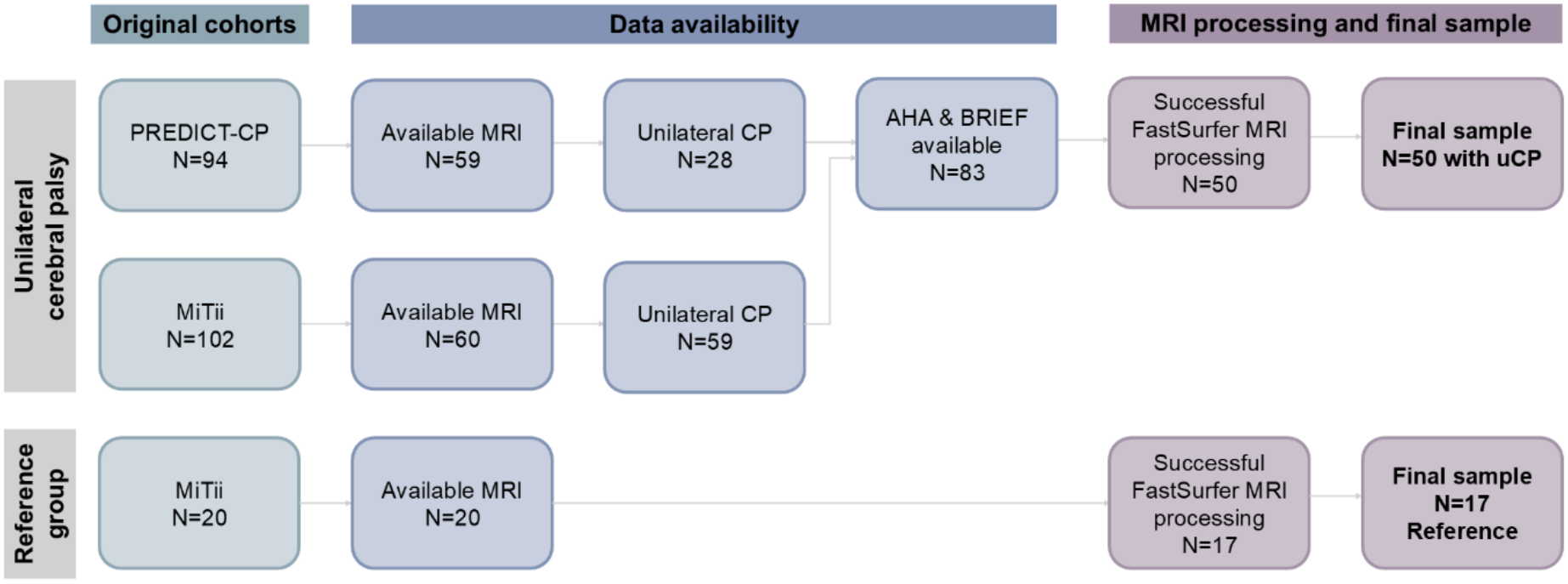
Flowchart illustrating the final included sample *N, sample size; AHA, Assisting Hand Assessment; BRIEF, Behavior Rating Inventory of Executive Function; uCP, unilateral cerebral palsy*.

The median age of the sample with uCP was 10.2 [3.3] years; 19 (38%) participants were female, 26 (52%) had right-sided motor impairment, and 48 participants were classified as MACS levels I or II. Lesion distribution was as follows: 31 (62%) exhibited unilateral lesions, 14 (28%) bilateral lesions, and five (10%) no identifiable lesions. The reference group had a median age of 11.2 [2.9] years and was right-handed. Demographic and clinical characteristics are summarized in **Table 1**.

**Table 1.** Demographic and clinical characteristics of the included participants.

| **Characteristics** | **Category** | **uCP, N=50, n (%)** | **Reference, N=17, n (%)** |
|---|---|---|---|
| **Cohort** | PREDICT-CP | 22 (44%) | 0 (0%) |
|  | MiTii | 28 (56%) | 17 (100%) |
| **Age** | Median age [IQR] in years | 10.2 [3.3] | 11.2 [2.9] |
|  | Age range in years | 8.02 - 17.3 | 7.60 – 15.8 |
| **Sex** | Female, Male | 19 (38%), 31 (62%) | 8 (47%), 9 (53%) |
| **Side of impairment** | Right, Left | 26 (52%), 24 (48%) | NA |
| **Lesion distribution** | Unilateral injury | 31 (62%) | NA |
|  | Bilateral injury | 14 (28%) | NA |
|  | No identifiable injury | 5 (10%) | NA |
| **MACS** | Level I, Level II, Level III | 28 (56%), 20 (40%), 2 (4%) | NA |
| **ASD** | Yes, No | 1 (2%), 49 (98%) | NA |
| **ADHD** | Yes, No | 2 (4%), 48 (96%) | NA |
| **ID** | Yes, No | 7 (14%), 43 (86%) | NA |
| **AHA (logits)** | Mean (SD), Lower - Upper scores | 73.5 (15.2), 40 - 100 | NA |
| **BRIEF (T-scores)** | Mean (SD), Lower - Upper scores |  |  |
|  | *Inhibition* | 56.2 (12.5), 40 - 92 | NA |
|  | *Flexibility* | 59.4 (11.7), 41 - 84 | NA |
|  | *Emotional control* | 58.5 (12.3), 38 - 75 | NA |
|  | *Initiative* | 57.8 (12), 35 - 83 | NA |
|  | *Working memory* | 61.1 (11.5), 39 - 90 | NA |
|  | *Planning & organization* | 58.4 (11.5), 33 - 89 | NA |
|  | *Order* | 54.6 (10.5), 33 - 73 | NA |
|  | *Monitor* | 56.6 (11.3), 34 - 78 | NA |
|  | *BRI* | 59.2 (12), 38 - 77 | NA |
|  | *MCI* | 59.1 (11.2), 42 - 78 | NA |
|  | *GEC* | 59.8 (11.1), 40 - 86 | NA |

*uCP, unilateral cerebral palsy; MACS, Manual Ability Classification System; ASD, autism spectrum disorder; ADHD, attention deficit hyperactivity disorder; ID, intellectual disability, AHA, Assisting Hand Assessment; BRIEF, Behavior Rating Inventory of Executive Function; IQR, interquartile range; SD, standard deviation; BRI, Behavior Regulation index; MCI, Metacognition index; GEC, Global Executive Composite; N, sample size; NA, not applicable.*

Compared with the included participants, excluded participants with uCP showed lower AHA scores (included:73.5±15.2, excluded: 60.6±16.9; p=0.001), whereas no significant differences were observed for BRIEF subscales (p≥0.053), suggesting an underrepresentation of children with poorer bimanual performance in the final sample. Additional characteristics of included and excluded participants and the distribution of segmentation errors are provided in **Tables A2** and **A3**.

### Regional morphometric and interhemispheric differences

An overview of the significant findings is provided in **Figure 4**, while the magnitude and direction of between- and within-group differences are illustrated in **Figure 5**. Detailed contrast estimates are presented in **Table A4**.

**Figure 4.**
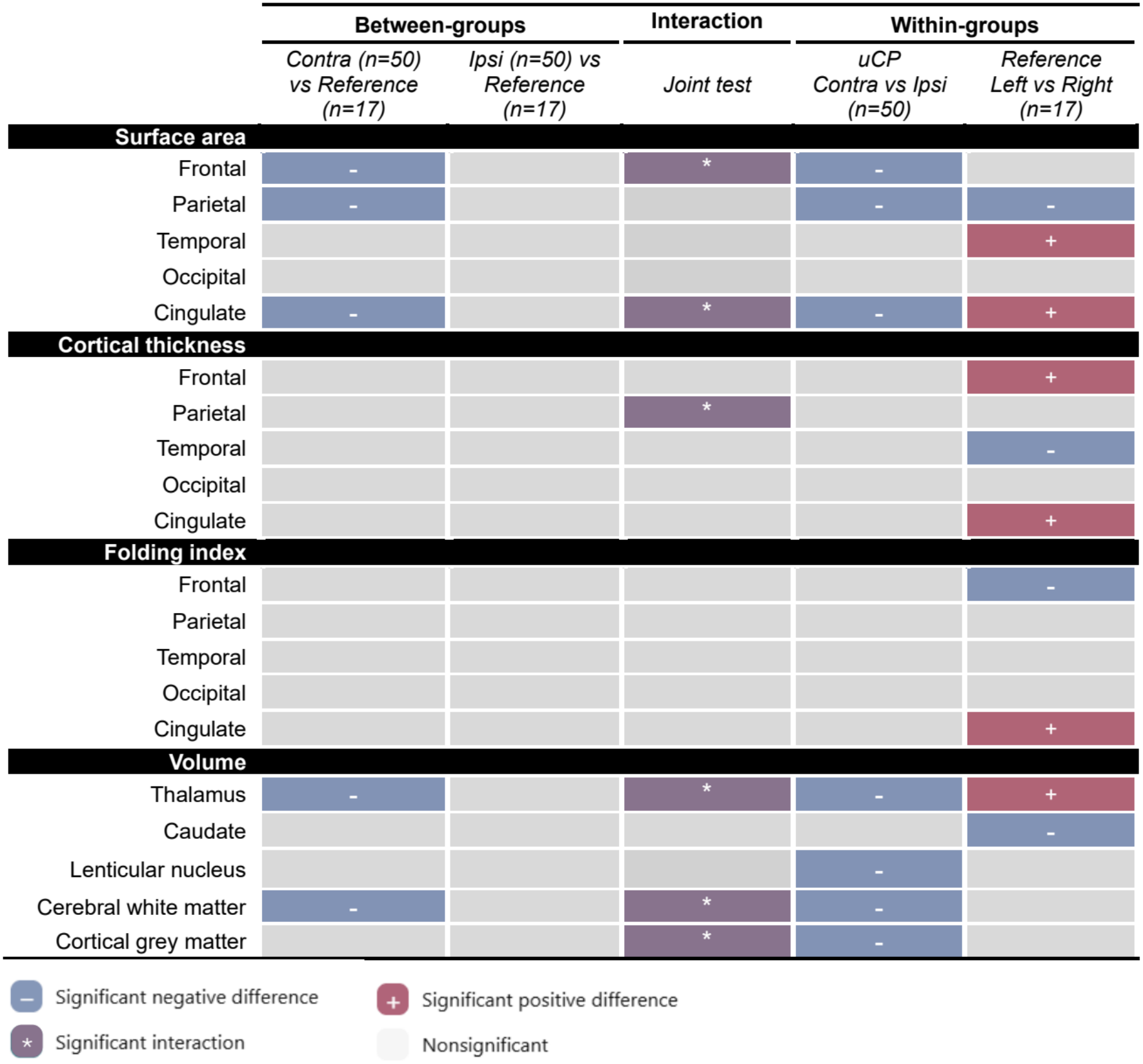
Overview of significant regional morphometric differences across between-group, within-group and group-by-hemisphere interactions *Contra, contralateral; Ipsi, ipsilateral; n, sample size; uCP, unilateral cerebral palsy*

**Figure 5.**
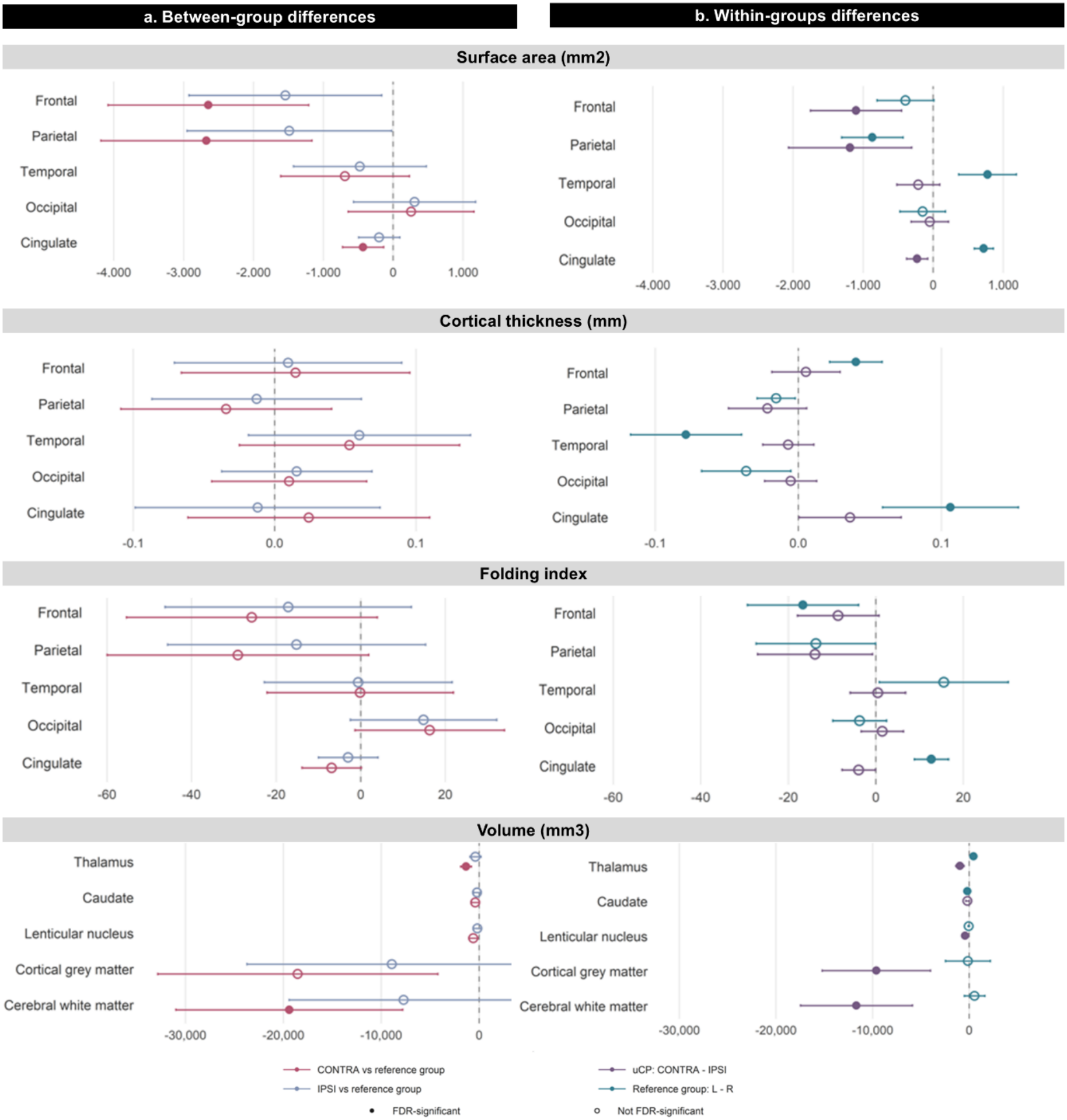
Estimated regional morphometric differences between and within the uCP and reference groups *CONTRA, hemisphere contralateral to the affected hand; IPSI, hemisphere ipsilateral to the affected hand; uCP, unilateral cerebral palsy; L-R, left minus right; eTIV, estimated total intracranial volume; FDR, false discovery rate*.

#### Between-group differences

Compared with the reference group, children with uCP exhibited smaller surface area in the contralateral hemisphere in the frontal (pFDR=0.014), parietal (pFDR=0.014) and cingulate surface (pFDR=0.043), together with lower thalamic (pFDR<0.001) and cerebral white matter volume (pFDR=0.018). No significant between-group differences were observed for the ipsilateral hemisphere (pFDR≥0.147).

#### Within-group differences

Within the uCP group, significant interhemispheric differences showed consistently lower morphometric values in the contralateral hemisphere. Specifically, smaller surface area was observed in the frontal (pFDR=0.004) and parietal lobes (pFDR=0.024) and cingulate region (pFDR=0.010), alongside smaller cortical grey matter (pFDR=0.004), cerebral white matter (pFDR=0.001), thalamic (pFDR<0.001) and lenticular nucleus volumes (pFDR=0.043). Interhemispheric differences in the reference group were bidirectional and mainly concentrated on cortical measures. The left hemisphere exhibited greater temporal (pFDR=0.004) and cingulate surface area (pFDR<0.001), frontal (pFDR=0.001) and cingulate cortical thickness (pFDR=0.001), cingulate folding index (pFDR<0.001) and thalamic volume (pFDR<0.001). Conversely, the right hemisphere exhibited greater temporal cortical thickness (pFDR=0.002), parietal surface area (pFDR=0.003), frontal folding index (pFDR=0.033) and caudate volume (pFDR=0.001).

#### Group-by-hemisphere interactions

Significant group-by-hemisphere interactions were identified for frontal (pFDR=0.021) and cingulate surface area (pFDR=0.009), parietal cortical thickness (pFDR<0.001), cortical grey matter (pFDR=0.017), cerebral white matter (pFDR=0.007) and thalamic volumes (pFDR=0.002). For all significant interactions except parietal cortical thickness, post-hoc interaction contrasts showed a consistent pattern across motor-impairment sides. Relative to the reference group, children with uCP showed greater morphometric reductions in the contralateral hemisphere, irrespective of whether the contralateral hemisphere corresponded anatomically to the left or right hemisphere. Following FDR correction of the post-hoc interaction contrasts, this pattern reached significance for cerebral white matter (pFDR=0.024) and thalamic volumes (pFDR=0.022) in children with right-sided motor impairment, and for cingulate surface area (pFDR=0.024) in children with left-sided motor impairment. For parietal cortical thickness, the direction differed according to the side of motor impairment, with statistical significance retained only in children with left-sided motor impairment (pFDR<0.001). Overall, these findings indicate that the interhemispheric morphometric differences observed in uCP were not fully explained by the anatomical left/right asymmetries present in the reference group and were predominantly characterized by greater reductions in the contralateral hemisphere. **Figure 6** illustrates the significant interactions found in the LMMs.

**Figure 6.**
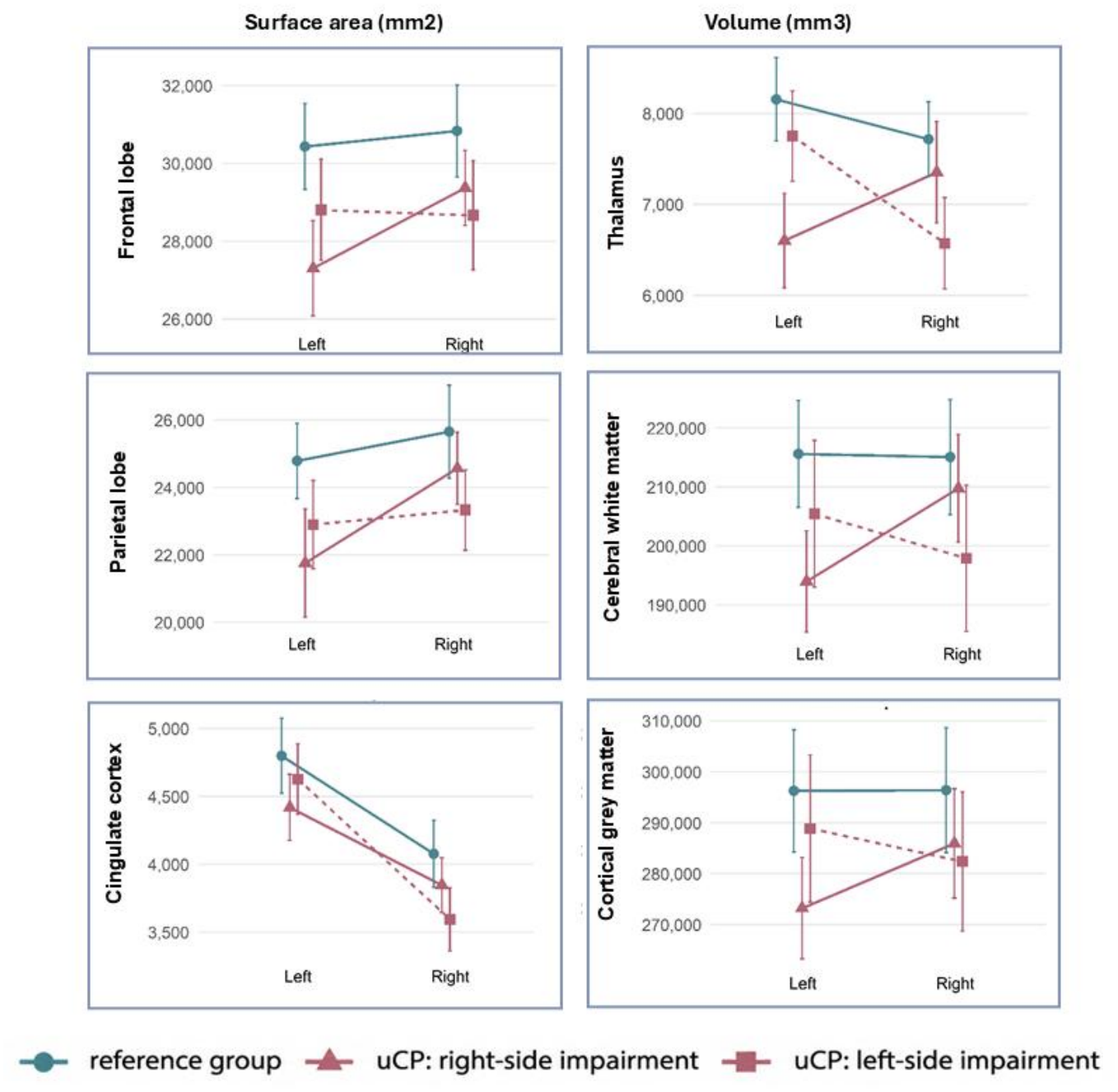
Significant group-by-hemisphere interactions *uCP, unilateral cerebral palsy*

### Prediction of functional outcomes based on brain morphometry in unilateral CP

Elastic-net models based on clinically defined hemispheres (contralateral/ipsilateral) showed limited out-of-sample predictive performance across the functional outcomes (**Table 2**). For AHA, the full morphometric model yielded a positive out-of-sample R^2^ (median R^2^=0.045), while for all BRIEF subscales, out-of-sample R^2^ values of the models were negative (median R^2^ range: -0.257 to -0.060). Similar findings emerged when morphometric measures were organized according to anatomical hemispheres (left/right; **Table A5**). The full model yielded a median out-of-sample R² of 0.002 for the AHA, while all BRIEF subscales showed negative values (R² range: -0.249 to -0.096). Overall, incorporating morphometric measures did not consistently improve predictive performance compared with the covariate-only models.

**Table 2.**
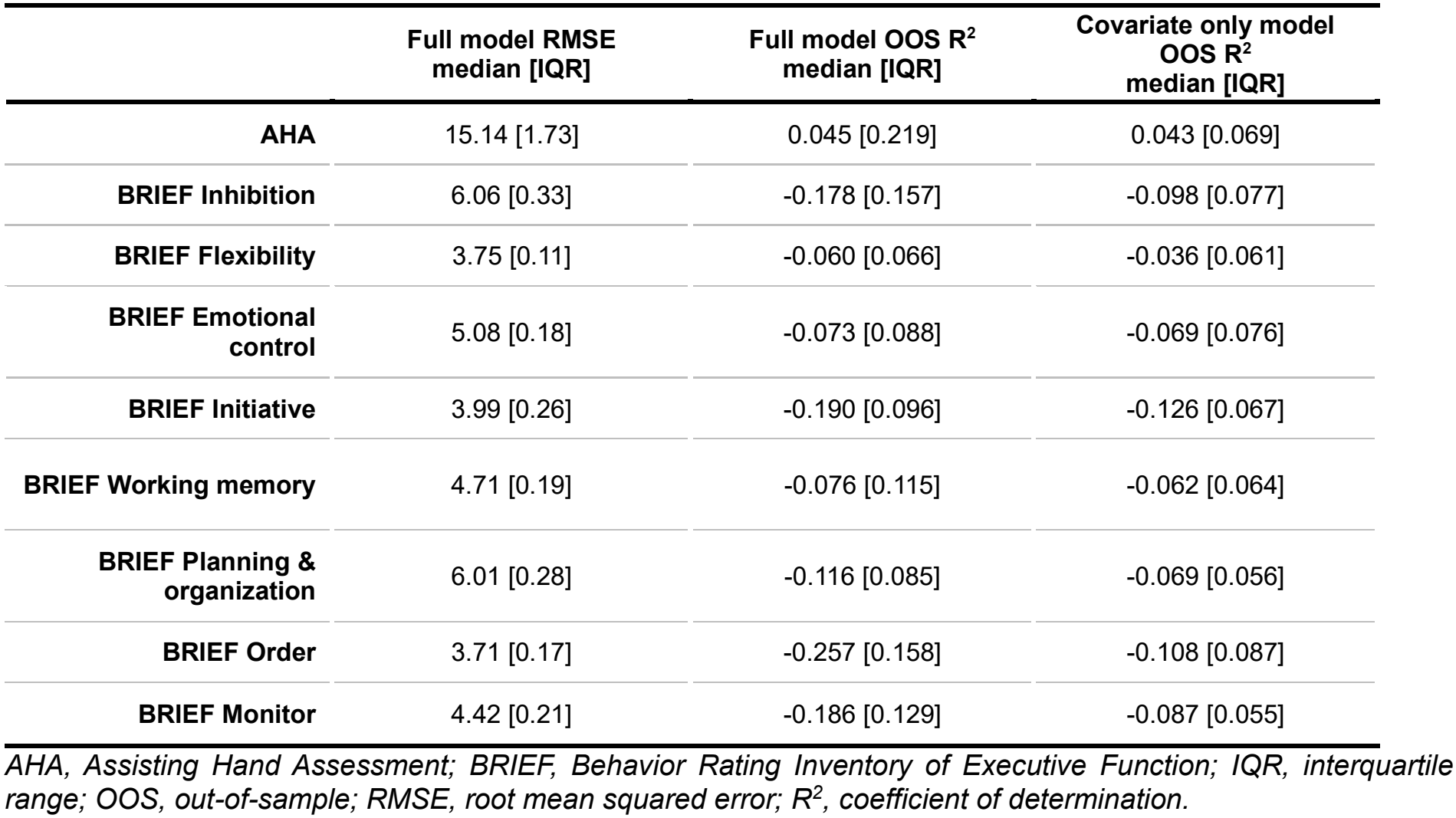
Performance of elastic-net regression models based on clinically defined hemispheres (contralateral/ipsilateral)

### Relation between functional outcomes and brain morphometry in unilateral CP

Upon 5% FDR correction, none of the associations between contralateral or ipsilateral morphometric measures and bimanual performance or daily-life EF remained statistically significant (**Table A6**, pFDR≥0.248).

## DISCUSSION

In this exploratory study, we investigated regional morphometric interhemispheric differences in children and adolescents with uCP, using a typically developing group for reference. We further examined the predictive value of regional morphometry for bimanual performance and daily-life EF and its associations with these functional outcomes. Despite distributed morphometric reductions predominantly affecting the contralateral hemisphere, regional morphometry provided little predictive value for bimanual performance and daily-life EF, and no regional brain-function associations remained significant following correction for multiple comparisons. These findings highlight a dissociation between anatomical differences at the group level and functional variability at the individual level.

First, comparisons between uCP and the reference group revealed smaller surface area and volumes in the contralateral hemisphere in uCP, with no significant differences identified in the ipsilateral hemisphere. This pattern is broadly consistent with (Simarro et al., 2025), who reported lower lesion-free volumes in the affected hemisphere across subcortical structures and cortical grey and white matter regions. The present findings complement this volumetric characterization by identifying reductions in frontal, parietal and cingulate surface area, together with lower thalamus and cerebral white matter volumes, supporting the distributed anatomical involvement accompanying predominantly unilateral motor impairments (Pagnozzi et al., 2020). Interestingly, neither cortical thickness nor folding index showed significant between-group differences. However, the absence of such differences should not be interpreted as evidence of unaffected cortical development. Cortical thickness and surface area follow distinct developmental trajectories and are influenced by partly distinct biological mechanisms (Panizzon et al., 2009; Wierenga et al., 2014). The observed reductions in surface area may therefore reflect tissue loss or altered cortical expansion without necessarily being accompanied by changes in the thickness of the retained cortex.

Interhemispheric morphometric differences are not exclusive to individuals with brain injury. In typical development, hemispheric asymmetries are common, region-specific (Kurth et al., 2024), and occur in both directions, reflecting typical cerebral lateralization (Guadalupe et al., 2017; Kong et al., 2018). A similar pattern was evident in our reference group, with bidirectional interhemispheric differences predominantly involving cortical measures. In uCP, by contrast, all significant interhemispheric differences reflected lower morphometric values in the contralateral hemisphere, suggesting a more systematic asymmetry pattern than that observed in typical development. Although the predominantly contralateral reductions in uCP likely reflect, at least partly, the direct consequences of early brain injury, subsequent neurodevelopmental processes in both hemispheres may also contribute to the observed interhemispheric patterns. Previous studies have reported morphological alterations in the less-affected hemisphere following early brain injury, which have been discussed as potential indicators of structural reorganization (Al Harrach et al., 2019; Pagnozzi, Dowson, Fiori, et al., 2016). Thus, the observed interhemispheric differences in uCP may reflect a combination of injury-related tissue alterations and subsequent neurodevelopmental reorganization. However, these mechanisms cannot be distinguished within the present cross-sectional study. Longitudinal designs are needed to disentangle the direct anatomical consequences of early brain injury from subsequent alterations in brain development and potential compensatory reorganization.

To further understand these differences, we examined whether interhemispheric patterns in uCP differed from those in the reference group. The significant group-by-hemisphere interactions demonstrated that, for several morphometric measures, the interhemispheric differences in uCP deviated from the corresponding anatomical left/right differences in the reference group. For most of these measures, the post-hoc interaction contrasts were consistent in direction, indicating greater morphometric reductions relative to the reference group in the contralateral hemisphere, irrespective of whether this corresponded to the left or right hemisphere. Although individual contrasts did not consistently reach statistical significance, this pattern suggests that interhemispheric morphometric differences in uCP are closely associated with the side of motor impairment rather than anatomical laterality alone (Postic et al., 2024). Parietal cortical thickness represented an exception, with the direction of interaction contrasts varying according to the side of motor impairment.

Despite the anatomical differences observed in uCP, bilateral regional morphometry provided little additional predictive value for bimanual performance and daily-life EF. Organizing morphometric measures according to clinical laterality may obscure anatomically lateralized brain-function relationships. This may be particularly relevant to EF, given the frontal anatomical asymmetries observed in our reference group. Nevertheless, similar findings emerged when morphometric measures were organized according to either clinically defined (contralateral/ipsilateral) or anatomical hemispheres (left/right), suggesting that the limited predictive performance was not specific to how hemispheric information was represented. Although some previous studies have reported associations between regional brain characteristics and functional outcomes (Pagnozzi, Dowson, Doecke, et al., 2016; Pagnozzi, Dowson, Fiori, et al., 2016; Pagnozzi et al., 2023), such relationships do not necessarily translate into accurate prediction in unseen individuals (Shmueli, 2010). In the present study, the limited predictive performance was also accompanied by an absence of significant morphometry-function associations, following correction for multiple testing. These findings are consistent with (Shinde et al., 2023) who reported cortical morphometric alterations in the less-affected hemisphere following perinatal stroke, without corresponding associations with bimanual performance or daily-life EF. Our study extends this observation by considering morphometric measures from both hemispheres. Together, these findings highlight the distinction between anatomical characteristics that differentiate populations and those that capture functional variability within a population.

Several neurobiological considerations may help explain this dissociation. Morphometric measures describe macroscopic geometric characteristics of individual brain regions and structures (Rebsamen et al., 2020), but do not directly quantify the integrity of connecting pathways, or the functional organization of the networks in which they participate (Sporns, 2013). Importantly, tissue preservation should not be equated with functional integrity. Following early brain injury, retained tissue develops within an altered neurodevelopmental environment and may undergo atypical activity-dependent refinement and reorganization (Artzi et al., 2016; Jaspers et al., 2016). Such processes may be compensatory but do not necessarily support efficient function. Consequently, individuals with comparable regional morphometric characteristics may differ substantially in the organization and integrity of the neural networks supporting their functional abilities. Both bimanual performance and EF rely on distributed neural networks (Niendam et al., 2012; Swinnen & Wenderoth, 2004), and their relationships with regional brain morphology may therefore be indirect. This may be particularly relevant to daily-life EF, as assessed by the BRIEF, which reflects behaviors expressed in everyday conditions and are shaped by cognitive capacity, task demands, environmental expectations and available support (Soto et al., 2020; Toplak et al., 2013). Multimodal investigations integrating regional morphometry with measures of structural and functional connectivity may therefore provide a more comprehensive understanding of functional variability in uCP.

A strength of the present study is the exploration of cortical and subcortical morphometric measures in both hemispheres within the same cohort, distinguishing regional anatomical differences from individual-level functional prediction and association. The consideration of both clinical laterality (contralateral/ipsilateral) and anatomical hemispheres (left/right) further allowed us to contextualize morphometric differences in uCP against the reference. We intentionally focused on quantitative morphometric measures only, enabling the assessment of their explanatory value in isolation from established lesion descriptors.

This study also highlights methodological challenges in applying automated morphometric pipelines to both structurally atypical and typically developing brains. Similar difficulties have been reported in previous studies, including failures in cortical surface reconstruction, challenges in segmenting brains with extensive lesions, and the consequent restriction of some morphometric analyses to the ipsilateral hemisphere (Reid et al., 2016; Shinde et al., 2023; Simarro et al., 2025). Thirty-three participants with uCP were excluded because of unsuccessful segmentation or surface reconstruction, and excluded participants had poorer bimanual performance than those retained in the final sample. Brain pathology severity impacting image-processing methods may therefore have restricted the anatomical variability represented in the final sample, introducing some degree of selection bias. Nevertheless, substantial functional variability remained, with AHA scores of the included sample ranging from 40 to 100 logits. Importantly, three participants of the reference group were also excluded due to right-frontal under-segmentation, indicating that at least some processing failures were not specific to lesion-related anatomy but more likely due to acquisition (e.g., scanner artefact). Lesion-aware approaches such as FastSurfer-LIT (Pollak et al., 2025) provide important opportunities for studying morphometry in structurally atypical brains, but their limited success in resolving segmentation failures in the present study underscores the need for further methodological improvements. Further considerations include the modest sample, particularly for the reference group. Regularized regression and repeated cross-validation in uCP were used to reduce overfitting and dependence on a single data partition, but they cannot overcome limited underlying signal or sample size. Additionally, daily-life EF were assessed using a parent-report measure. Future studies using performance-based assessments that directly tap into cognitive capacity may help determine whether morphometric relationships generalize across different EF dimensions. Overall, the present findings should be used to guide larger, more targeted regional and multimodal investigations, rather than individual clinical prediction or causal interpretation.

## Acknowledgements

We wish to thank all participants and their families willing to participate. The authors acknowledge the use of ChatGPT (OpenAI, San Francisco, CA, USA) to assist with language editing (e.g., provision of synonyms, sentence structure improvement, readability) and the generation of the brain icons in Figure 1, panel B. All generated content was manually checked for accuracy.

## Statements and Declarations

### Author contributions

AK: Conceptualization, Data Curation, Formal Analysis, Methodology, Visualization, Writing - Original Draft, and Writing - Review & Editing; RNB: Conceptualization, Funding Acquisition, Methodology, Project Administration, Resources, Writing - Review & Editing; KP: Conceptualization, Methodology, Resources, Software, Writing - Review & Editing; EO, DB, LM: Conceptualization, Methodology, Writing - Review & Editing; LS, KW: Methodology, Writing - Review & Editing; HF: Conceptualization, Methodology, Supervision, Writing - Review & Editing; AP: Conceptualization, Methodology, Resources, Software, Supervision, Writing - Review & Editing

### Data availability

Data can be provided upon reasonable request, due to legal data sharing restrictions.

### Ethics approval

This is a cross-sectional study using data from two population-based cohorts of the University of Queensland, Brisbane, Australia, namely, MiTii study (2011-2014) (Boyd et al., 2013) and PREDICT-CP study (2016-2020) (Boyd et al., 2017). Approval was granted from the Ethics Committee of The University of Queensland and Children’s Health Queensland (HREC/14/QRCH/329; HREC/11/QRCH/35). All legal guardians provided informed consent for participants’ inclusion. An additional low-risk ethics review was conducted by the Research Ethics and Integrity department of The University of Queensland for the present study (2026/HE010712).

### Consent to participate

All legal guardians provided consent for participation in this study while children over the age of 12 years also assented in accordance with the Declaration of Helsinki.

