## Appendix for "Bilateral cortical and subcortical morphometry in unilateral cerebral palsy: distributed hemispheric alterations but limited functional prediction"

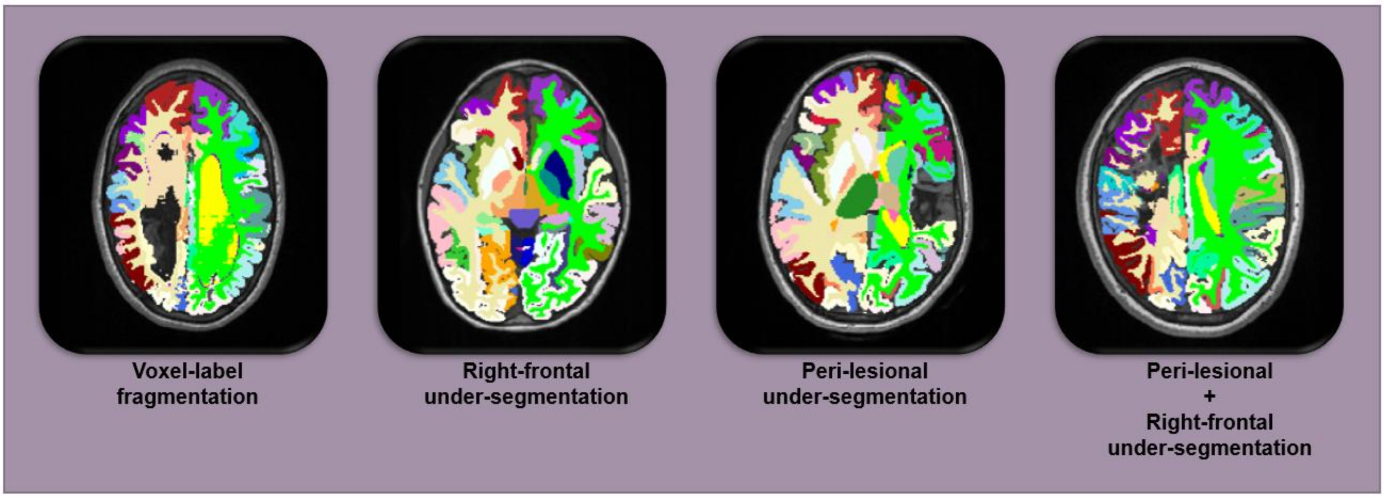


**Figure A1.** Types of segmentation or surface-reconstruction errors

**Table A2.** Overview of demographic and clinical characteristics of included and excluded participants with unilateral cerebral palsy

| Characteristics | Category | Included uCP N=50, n (%) | Excluded uCP N=37, n (%) | |
|---|---|---|---|---|
| **Cohort** | MiTii | 28 (46%) | 32 (86%) | |
| | PREDICT-CP | 22 (44%) | 5 (14%) | |
| **Age** | Median age [IQR] | 10.2 [3.3] | 11.0 [1.46] | |
| | Age range in years | 8.02 - 17.3 | 8.01-13.9 | |
| **Sex** | Female, Male | 19 (38%), 31 (62%) | 19 (51%), 18 (49%) | |
| **Side of impairment** | Right, Left | 26 (52%), 24 (48%) | 22 (59%), 15 (41%) | |
| **MACS** | Level I, II, III | 28 (56%), 20 (40%), 2 (4%) | 10 (27%), 24 (65%), 3 (8%) | |
| **ASD** | Yes, No | 1 (2%), 49 (98%) | 0 (0%), 37 (100%) | |
| **ADHD** | Yes, No | 2 (4%), 48 (96%) | 1 (3%), 36 (97%) | |
| **ID** | Yes, No | 7 (14%), 43 (86%) | 9 (24%), 28 (76%) | |
| | | | | **Age-adjusted group p-value** |
| **AHA (logits)** | Mean (SD), Lower - Upper scores | 73.5 (15.2), 40 - 100 | 60.6 (16.9), 37 - 90 | ***0.001**** |
| **BRIEF (T-scores)** | Mean (SD), Lower - Upper scores | | | |
| | *Inhibition* | 56.2 (12.5), 40 - 92 | 52.9 (12.5), 40 - 88 | *0.094* |
| | *Flexibility* | 59.4 (11.7), 41 - 84 | 56.8 (12.7), 39 - 91 | *0.098* |
| | *Emotional control* | 58.5 (12.3), 38 - 75 | 53.8 (12), 40 - 88 | *0.465* |
| | *Initiative* | 57.8 (12), 35 - 83 | 58.2 (10.6), 38 - 81 | *0.122* |
| | *Working memory* | 61.1 (11.5), 39 - 90 | 59.1 (12), 43 - 82 | *0.133* |
| | *Planning & organization* | 58.4 (11.5), 33 - 89 | 57.8 (12.1), 41 - 80 | *0.304* |
| | *Order* | 54.6 (10.5), 33 - 73 | 52.1 (10.7), 34 - 67 | *0.068* |
| | *Monitor* | 56.6 (11.3), 34 - 78 | 54.5 (11.6), 41 - 81 | *0.199* |
| | *BRI* | 59.2 (12), 38 - 77 | 55.0 (11.9), 41 - 93 | *0.053* |
| | *MCI* | 59.1 (11.2), 42 - 78 | 57.6 (11.8), 39 - 80 | *0.094* |
| | *GEC* | 59.8 (11.1), 40 - 86 | 56.8 (11.9), 41 - 88 | *0.058* |

*MACS, Manual Ability Classification System; ASD, autism spectrum disorder; ID, intellectual disability, AHA, Assisting Hand Assessment; BRIEF, Behavior Rating Inventory of Executive Function; IQR, interquartile range; SD, standard deviation; BRI, Behavior Regulation index; MCI, Metacognition index; GEC, Global Executive Composite; N, sample size.*

**Table A3.** Categorization of unsuccessful segmentation cases in unilateral cerebral palsy

| | Right-frontal undersegmentation (n=18) | Perilesional undersegmentation (n=8) | Voxel-level label fragmentation (n=5) | Combination right-frontal segmentation & perilesional undersegmentation (n=2) |
|---|---|---|---|---|
| **Cohort**<br>*MiTii, PREDICT-CP* | n=17, n=1 | n=7, n=1 | n=4, n=1 | n=2, n=0 |
| **Sex**<br>*Female, Male* | n=7, n=11 | n=4, n=4 | n=5, n=0 | n=0, n=2 |
| **Side of impairment**<br>*Right, Left* | n=8, n=10 | n=6, n=2 | n=3, n=2 | n=2, n=0 |

**Table A4.** Estimated morphometric differences between and within groups and joint interaction tests derived from linear mixed-effects models

| | **Between-group differences** | | **Within-group differences** | | **Interaction** |
|---|---|---|---|---|---|
| | **CONTRA vs reference**<br>***Estimated difference (95%CI), FDRp-value*** | **IPSI vs reference**<br>***Estimated difference (95%CI), FDRp-value*** | **uCP (C−I)**<br>***Estimated difference (95%CI), FDRp-value*** | **Reference (L−R)**<br>***Estimated difference (95%CI), FDRp-value*** | **F; pFDR** |
| **Surface area ($mm^2$)** | | | | | |
| Frontal | −2647 (−4083, −1211)<br>**0.014** | −1545 (−2924, −165)<br>0.147 | −1102 (−1751, −453)<br>**0.004** | −397 (−803, 9)<br>0.085 | 5.73<br>**0.021** |
| Parietal | −2676 (−4186, −1165)<br>**0.014** | −1489 (−2953, −24)<br>0.186 | −1187 (−2065, −309)<br>**0.024** | −870 (−1307, −432)<br>**0.003** | 3.62<br>0.101 |
| Temporal | −690 (−1610, 231)<br>0.320 | −476 (−1428, 475)<br>0.479 | −214 (−519, 92)<br>0.222 | 775 (364, 1187)<br>**0.004** | 2.53<br>0.140 |
| Occipital | 256 (−644, 1157)<br>0.688 | 305 (−568, 1178)<br>0.640 | −49 (−315, 217)<br>0.749 | −150 (−474, 175)<br>0.415 | 1.05<br>0.420 |
| Cingulate | −432 (−725, −138)<br>**0.043** | −201 (−496, 94)<br>0.354 | −230 (−381, −80)<br>**0.010** | 721 (586, 857)<br>**<0.001** | 7.39<br>**0.009** |
| **Cortical thickness (mm)** | | | | | |
| Frontal | 0.015 (−0.066, 0.096)<br>0.809 | 0.009 (−0.071, 0.090)<br>0.854 | 0.005 (−0.019, 0.029)<br>0.710 | 0.040 (0.022, 0.059)<br>**0.001** | 0.45<br>0.638 |
| Parietal | −0.034 (−0.109, 0.040)<br>0.506 | −0.013 (−0.087, 0.061)<br>0.809 | −0.022 (−0.049, 0.006)<br>0.168 | −0.016 (−0.029, −0.002)<br>0.053 | 14.01<br>**<0.001** |
| Temporal | 0.053 (−0.025, 0.131)<br>0.354 | 0.060 (−0.019, 0.139)<br>0.320 | −0.007 (−0.025, 0.011)<br>0.508 | −0.079 (−0.117, −0.040)<br>**0.002** | 1.92<br>0.199 |
| Occipital | 0.010 (−0.045, 0.065)<br>0.809 | 0.016 (−0.038, 0.069)<br>0.688 | −0.005 (−0.024, 0.013)<br>0.616 | −0.036 (−0.068, −0.005)<br>0.053 | 0.58<br>0.626 |
| Cingulate | 0.024 (−0.061, 0.110)<br>0.688 | −0.012 (−0.099, 0.074)<br>0.841 | 0.036 (0.001, 0.072)<br>0.081 | 0.106 (0.059, 0.154)<br>**0.001** | 2.04<br>0.190 |
| **Folding index** | | | | | |
| Frontal | −26 (−55, 4)<br>0.239 | −17 (−46, 12)<br>0.397 | −9 (−18, 1)<br>0.103 | −17 (−29, −4)<br>**0.033** | 2.54<br>0.140 |
| Parietal | −29 (−60, 2)<br>0.212 | −15 (−46, 15)<br>0.479 | −14 (−27, −1)<br>0.077 | −14 (−27, 0)<br>0.082 | 2.55<br>0.140 |
| Temporal | 0 (−22, 22)<br>0.990 | −1 (−23, 22)<br>0.982 | 0 (−6, 7)<br>0.897 | 16 (1, 30)<br>0.077 | 0.47<br>0.638 |
| Occipital | 16 (−1, 34)<br>0.212 | 15 (−2, 32)<br>0.239 | 1 (−3, 6)<br>0.616 | −4 (−10, 2)<br>0.283 | 3.21<br>0.125 |
| Cingulate | −7 (−14, 0)<br>0.198 | −3 (−10, 4)<br>0.545 | −4 (−8, 0)<br>0.081 | 13 (9, 17)<br>**<0.001** | 2.89<br>0.133 |
| **Volumes ($mm^3$)** | | | | | |
| Thalamus | −1347 (−1890, −804)<br>**<0.001** | −382 (−946, 181)<br>0.354 | −965 (−1384, −546)<br>**<0.001** | 438 (337, 539)<br>**<0.001** | 10.47<br>**0.002** |
| Caudate | −409 (−794, −25)<br>0.168 | −225 (−580, 130)<br>0.372 | −184 (−372, 4)<br>0.085 | −187 (−266, −107)<br>**0.001** | 2.41<br>0.145 |
| Lenticular nucleus | −608 (−1079, −137)<br>0.075 | −193 (−584, 199)<br>0.479 | −415 (−757, −74)<br>**0.043** | −54 (−124, 16)<br>0.168 | 2.92<br>0.133 |
| Cerebral WM | −19401 (−30979, −7822)<br>**0.018** | −7723 (−19419, 3972)<br>0.357 | −11677 (−17465, −5889)<br>**0.001** | 551 (−511, 1613)<br>0.359 | 8.12<br>**0.007** |
| Cortical GM | −18539 (−32844, −4235)<br>0.075 | −8926 (−23728, 5876)<br>0.395 | −9613 (−15213, −4014)<br>**0.004** | −144 (−2464, 2175)<br>0.897 | 6.23<br>**0.017** |

*CONTRA, hemisphere contralateral to the affected hand; IPSI, hemisphere ipsilateral to the affected hand; uCP, unilateral cerebral palsy; C–I, contralateral minus ipsilateral; L–R, left minus right; CI, confidence interval; F, F-statistic; pFDR, false discovery rate-adjusted p-value.*

**Table A5.** Performance of elastic-net regression models based on clinically defined hemispheres (left/right)

| | Full model RMSE<br>median [IQR] | Full model OOS $R^2$<br>median [IQR] | Covariate only model OOS $R^2$<br>median [IQR] |
|---:|:---:|:---:|:---:|
| **AHA** | 14.76 [0.62] | 0.002 [0.058] | 0.031 [0.063] |
| **BRIEF Inhibition** | 5.96 [0.27] | −0.155 [0.118] | −0.078 [0.060] |
| **BRIEF Flexibility** | 3.86 [0.19] | −0.104 [0.096] | −0.061 [0.062] |
| **BRIEF Emotional control** | 5.13 [0.27] | −0.130 [0.116] | −0.121 [0.109] |
| **BRIEF Initiative** | 3.94 [0.13] | −0.164 [0.090] | −0.123 [0.047] |
| **BRIEF Working memory** | 4.66 [0.18] | −0.096 [0.070] | −0.060 [0.048] |
| **BRIEF Planning & organization** | 6.07 [0.26] | −0.131 [0.078] | −0.081 [0.075] |
| **BRIEF Order** | 3.73 [0.29] | −0.249 [0.169] | −0.140 [0.122] |
| **BRIEF Monitor** | 4.33 [0.22] | −0.161 [0.107] | −0.131 [0.050] |

*AHA, Assisting Hand Assessment; BRIEF, Behavior Rating Inventory of Executive Function; IQR, interquartile range; OOS, out-of-sample; RMSE, root mean squared error; $R^2$, coefficient of determination.*

**Table A6.** Partial correlation coefficients between morphometric measures and functional outcomes

| | | | AHA | Inhibition | Flexibility | Em. control | Initiative | Working memory | Planning | Order | Monitor |
|---|---|---|---|---|---|---|---|---|---|---|---|
| **Cortical surface area** | Frontal | Contralateral | -0.23 | 0.03 | 0.03 | -0.14 | 0.22 | -0.01 | 0.17 | 0.13 | -0.01 |
| | | Ipsilateral | -0.09 | -0.10 | 0.04 | -0.10 | 0.00 | -0.16 | 0.13 | 0.20 | 0.07 |
| | Parietal | Contralateral | -0.19 | -0.04 | 0.07 | -0.05 | 0.19 | -0.02 | 0.10 | -0.02 | -0.02 |
| | | Ipsilateral | -0.14 | -0.17 | 0.03 | -0.01 | -0.04 | -0.18 | 0.00 | 0.13 | -0.02 |
| | Temporal | Contralateral | -0.10 | 0.00 | 0.08 | 0.03 | 0.10 | 0.10 | 0.17 | 0.14 | 0.01 |
| | | Ipsilateral | -0.12 | 0.04 | 0.15 | 0.06 | 0.12 | 0.18 | **0.30** | 0.25 | 0.22 |
| | Occipital | Contralateral | -0.07 | 0.16 | 0.21 | -0.03 | 0.03 | 0.11 | 0.24 | 0.15 | 0.04 |
| | | Ipsilateral | -0.02 | 0.16 | 0.27 | -0.02 | 0.06 | 0.14 | 0.28 | 0.15 | 0.13 |
| | Cingulate | Contralateral | 0.04 | -0.10 | 0.06 | -0.01 | -0.14 | -0.23 | -0.16 | -0.09 | -0.10 |
| | | Ipsilateral | -0.25 | -0.18 | -0.02 | -0.17 | 0.20 | 0.09 | **0.29** | 0.18 | 0.05 |
| **Cortical thickness** | Frontal | Contralateral | 0.15 | -0.09 | -0.06 | 0.19 | -0.22 | -0.20 | **-0.31** | -0.12 | -0.24 |
| | | Ipsilateral | 0.03 | -0.03 | -0.28 | 0.08 | -0.18 | -0.18 | **-0.29** | -0.15 | -0.20 |
| | Parietal | Contralateral | 0.06 | 0.08 | 0.03 | 0.20 | 0.07 | -0.10 | -0.10 | 0.02 | -0.09 |
| | | Ipsilateral | 0.07 | 0.05 | -0.11 | 0.17 | 0.04 | -0.16 | -0.13 | 0.16 | -0.08 |
| | Temporal | Contralateral | 0.13 | 0.08 | 0.11 | 0.27 | 0.07 | -0.01 | -0.08 | 0.10 | 0.01 |
| | | Ipsilateral | 0.13 | 0.01 | 0.00 | 0.13 | -0.15 | -0.14 | **-0.33** | -0.16 | -0.24 |
| | Occipital | Contralateral | 0.04 | 0.07 | 0.06 | 0.14 | 0.03 | 0.06 | 0.05 | -0.06 | -0.16 |
| | | Ipsilateral | 0.20 | 0.09 | -0.02 | 0.15 | 0.01 | -0.03 | -0.10 | 0.01 | -0.12 |
| | Cingulate | Contralateral | 0.20 | -0.15 | -0.10 | 0.00 | -0.24 | -0.05 | -0.11 | -0.01 | -0.21 |
| | | Ipsilateral | 0.01 | -0.03 | -0.18 | 0.02 | -0.11 | 0.05 | -0.19 | -0.16 | -0.23 |
| **Folding index** | Frontal | Contralateral | -0.06 | 0.15 | 0.04 | -0.15 | 0.23 | 0.13 | 0.28 | 0.18 | 0.22 |
| | | Ipsilateral | -0.01 | 0.00 | 0.09 | -0.13 | 0.05 | 0.01 | 0.19 | 0.21 | 0.13 |
| | Parietal | Contralateral | -0.14 | 0.02 | 0.03 | -0.06 | 0.20 | -0.05 | 0.15 | 0.04 | 0.12 |
| | | Ipsilateral | -0.17 | -0.09 | 0.03 | -0.03 | 0.01 | -0.05 | 0.08 | 0.08 | 0.06 |
| | Temporal | Contralateral | -0.14 | 0.02 | -0.01 | -0.08 | 0.07 | 0.11 | 0.17 | 0.02 | 0.10 |
| | | Ipsilateral | -0.05 | 0.13 | 0.07 | 0.01 | 0.17 | 0.16 | **0.29** | **0.29** | **0.31** |
| | Occipital | Contralateral | 0.02 | 0.21 | 0.18 | -0.03 | -0.02 | 0.13 | 0.17 | 0.05 | 0.12 |
| | | Ipsilateral | 0.00 | 0.15 | 0.18 | -0.08 | 0.01 | 0.11 | 0.22 | 0.08 | 0.15 |
| | Cingulate | Contralateral | -0.05 | -0.14 | -0.02 | -0.08 | -0.11 | -0.25 | -0.18 | -0.13 | -0.06 |
| | | Ipsilateral | **-0.30** | -0.19 | -0.01 | -0.24 | 0.17 | 0.05 | 0.28 | 0.05 | 0.05 |
| **Volume** | Cortical grey matter | Contralateral | -0.01 | 0.03 | 0.11 | 0.02 | 0.14 | 0.01 | 0.08 | 0.08 | -0.07 |
| | | Ipsilateral | -0.04 | -0.12 | 0.04 | -0.04 | 0.01 | -0.09 | 0.10 | 0.21 | -0.03 |
| | Cerebral white matter | Contralateral | -0.14 | -0.09 | -0.01 | -0.14 | 0.08 | -0.03 | 0.08 | 0.06 | -0.16 |
| | | Ipsilateral | -0.03 | -0.22 | -0.07 | -0.19 | -0.02 | -0.10 | 0.11 | 0.23 | -0.11 |
| | Thalamus | Contralateral | -0.04 | -0.15 | -0.11 | -0.09 | -0.03 | -0.20 | -0.11 | -0.06 | **-0.32** |
| | | Ipsilateral | 0.18 | -0.14 | -0.18 | -0.04 | 0.10 | -0.05 | 0.25 | **0.38** | 0.15 |
| | Caudate | Contralateral | 0.00 | -0.03 | -0.08 | -0.11 | 0.13 | -0.03 | 0.13 | 0.24 | 0.04 |
| | | Ipsilateral | 0.14 | 0.05 | -0.06 | -0.06 | 0.11 | -0.12 | 0.12 | 0.14 | 0.12 |
| | Lenticular nucleus | Contralateral | -0.04 | 0.08 | -0.01 | 0.04 | 0.20 | 0.03 | 0.18 | 0.20 | 0.04 |
| | | Ipsilateral | 0.05 | 0.06 | 0.02 | 0.02 | 0.15 | -0.02 | 0.16 | 0.26 | 0.07 |

*Abbreviations: AHA, Assisting Hand Assessment; Em. Control, emotional control. Coefficients have been adjusted for age. The coefficients with grey background and in bold were significant before multiple testing correction.*
